# Anxiety and depression in patients with inflammatory bowel disease undergoing biologic therapy: a follow up study in the later phase of the COVID-19 pandemic

**DOI:** 10.64898/2026.12.10.26369916

**Authors:** Benoit Follin-Arbelet, Kristian Marling Moum, Bjørn Moum

## Abstract

**Objectives:** Restriction measures under the coronavirus (COVID-19) pandemic imposed practical changes to the routine medical care of patients with inflammatory bowel disease (IBD), potentially affecting their mental health. This cross-sectional study conducted in 2022 aimed to assess the association of patients experiences with anxiety and depression.

**Methods:** Patients undergoing biological treatment were recruited from the outpatient clinic at Oslo University Hospital in Norway. Data were collected using the Patient Health Questionnaire-9 (PHQ-9) and the Generalized Anxiety Disorder-7 questionnaire (GAD-7), and a supplementary questionnaire gathering clinical information and patient-reported experiences. Multiple logistic regression analyses were performed to assess associations.

**Results:** 609 patients were included. A moderate increase in the proportion of patients meeting the criteria for anxiety was observed compared to 2020, while the prevalence of depression remained stable. Severe COVID-19, lower self-reported quality-of-life (QoL), reporting difficulties with hospital visits due to restriction measures, and perceiving that restrictions were more invasive than for individuals without IBD were significantly associated with a higher risk of anxiety. Severe COVID-19, lower self-reported QoL, perceiving hospital visits as difficult due to restriction, finding that restrictions were more costly than for individuals without IBD, self-reported poor physical condition, unemployment or sick-leave, and the use of corticosteroids were associated with a higher risk of depression.

**Conclusion:** Severe COVID-19, reduced QoL or condition, concerns about restrictions and access to healthcare were associated with mental illness during the pandemic, emphasizing the importance of mental health screening for patients with IBD.

## Introduction

Inflammatory bowel diseases (IBD) are chronic inflammatory diseases of the gastrointestinal tract, the most prevalent types being Crohn’s disease (CD) and ulcerative colitis (UC). Patients with IBD undergoing biologics or immunosuppressant treatment require repeated visits to the infusion centre of the outpatient clinic. Throughout the coronavirus disease 19 (COVID-19) pandemic, individuals with chronic diseases commonly encountered practical challenges in managing their conditions due to the implementation of pandemic mitigation protocols in hospital settings.

Following the SARS-CoV-2 pandemic and the first lockdown in March 2020, an increase in the prevalence of symptoms of anxiety and depression was observed in the general population (1,2). Cohort studies in Norway found that anxiety levels were highest at the onset of the pandemic, and that that mental illness could be long-lasting in certain groups of patients (3,4). Socioeconomic difficulties and isolation may contribute to a higher risk of anxiety and depression (5,6). A Norwegian cohort found that having an underlying chronic disease, and isolation, were associated with increased mental distress (7).

Patients with IBD tend to have significantly poorer health-related quality of life compared to the general population, and a higher prevalence of anxiety and depression (8,9,10). During the pandemic, patients with pre-existing mental disorders were even more prone to worsening of their mental illness (2,6,7). This raised concerns that practical challenges within the outpatient clinic, combined with the uncertain risk posed by the emerging pathogen to patients with IBD could exacerbate health-related anxiety and negatively impact mental well-being. Identifying and responding to the psychological needs of patients would be essential for providing adequate healthcare.

Our previous study conducted at the start of the pandemic in the summer of 2020 revealed that concerns about pandemic mitigating measures, and clinical and sociodemographic factors, were associated with a higher risk of anxiety and depression among patients with IBD (11,12).

The situation in mid-2022 in Norway was different from the onset of the pandemic. Social distancing and pandemic mitigating measures were fully lifted in April 2022. Most patients had been vaccinated then and/or had contracted COVID-19 (13). Furthermore, research had clarified the risks the risks associated with IBD medical treatment in relation with COVID-19 were further, with generally reassuring findings (14). Considering these developments, it could be hypothesized that the mental health of patients with IBD had changed since 2020. Repeating our initial study two years after the start of the pandemic, this cross-sectional study aimed to investigate the association of anxiety and depression with the patients’ experience at the IBD outpatient clinic.

## Material and methods

Inclusion criteria and data collection were described previously (13). Consenting IBD patients (≥18 years of age) at the IBD outpatient clinic at Oslo University Hospital, a tertiary referral centre for the Southeast Health Region of Norway, were consecutively included from 1 May to 30 June 2022. Patients were excluded if they did not read or understand Norwegian. All patients were receiving regularly scheduled intravenous infusions of biologics or small molecule therapies at the outpatient clinic. Steroids and immunosuppressants were administered in accordance with established clinical practice guidelines.

Health personnel at the IBD clinic evaluated disease activity when needed, rated on the Mayo scale for UC and the Harvey-Bradshaw Index for CD. Remission was defined as a score of 0 for UC, and <5 for CD.

Participants reported their clinical information, including diagnosis, history of gastrointestinal surgery and medical treatment including treatment adherence.

The patients assessed their general condition during the previous day, categorised as unaffected, slightly reduced, poor, and very poor, and they reported quality of life (QoL) on a scale from 1 to 10.

They were asked about vaccination status against SARS-CoV-2, whether they had experienced COVID-19 disease and how severe their symptoms were, and how often they had worried about COVID-19 in the last 7 days.

Participants were invited to answer a questionnaire about their concerns and views on hospital consultations and their disease and medical treatment for IBD in relation with COVID-19. The questionnaire collected self-reported data on sociodemographic factors, including gender, age, marital status, education level, and employment status.

### Patient health questionnaire–9 (PHQ-9)

The PHQ-9 assesses symptoms of depression (15). The Norwegian questionnaire comprises nine items, each of which is scored on a 4-point Likert scale, with total scores ranging from 0 to 27. Higher scores indicate greater depression severity, and a score ≥10 or more indicates moderate or major depression (16). The PHQ-9 has been validated in an IBD population and has demonstrated good psychometric properties (17).

### Generalized anxiety disorder–7 questionnaire (GAD-7)

The GAD-7 was used to measure anxiety (18). The questionnaire comprises seven items scored on a 4-point Likert scale. Higher scores indicate greater anxiety severity, and a score ≥8 indicates clinically important anxiety (19). The questionnaire has been validated in Norwegian and IBD populations and has shown good psychometric properties (17, 18,19).

One missing item was considered enough to exclude corresponding GAD-7 and PHQ-9 scores.

### Statistical analysis methods

Differences between groups were tested with Pearson’s chi-square (*χ*^*2*^) test for categorical data, or with Fisher’s exact test when less than five counts were present. Continuous variables were tested using Wilcoxon rank sum test.

Univariate and multivariate logistic regression models were fitted to assess possible associations between depression and anxiety scores and selected variables, with a cut-off value ≥10 points on the PHQ-9 score and a cut-off value ≥8 points on the GAD-7 score. The associations between the outcome and the evaluated variables were stated as odds ratios (OR) with 95% confidence intervals (CI).

The evaluated variables were: age in categories <or ≥ 50 years; sex; IBD diagnosis; civil status, work status education level; history of COVID-19; reported Quality-of-Life above the median (≥8), general condition (dichotomized into unaffected or slightly reduced, and affected); remission; prescribed medications; history of surgery; frequency of worries about COVID-19 in the last week; and all questions regarding healthcare experience.

Multiple logistic regression with backward variable selection was used. Variables were included in the analyses when the smallest category numbered at least 20 individuals. Variables with most missing data (self-discontinued medications under the pandemic, remission) were not included in multiple variable regression models. The self-reported severity of COVID-19 was grouped in two categories for the regression model: little and moderately sick, and severely sick with or without hospitalization; civil status into married/in a relation or not; working status into: sick-leave/unemployed or not; condition into: unaffected and slightly reduced, or more affected. Variables with the lowest *p*-values in the previous step were included in the next step until only variables with *p*-values <0.05 were present.

All analyses were performed using R version 4.3.1.

## Results

The overall completeness (93%) and the internal coherence quality indicators were good (minimum Cronbach’s alpha is 0.87 for the PHQ-9 score).

Most patients in the study were diagnosed with CD (61%), and their self-reported QoL was lower compared to the patients with UC (mean 7.0 vs 7.6, p-value<0.006, data not shown) (Table 1 and 2). Fewer patients with CD than patients with UC reported an unaffected condition (49% vs 65%, p-value=0.001, data not shown), and 78% of all patients were in remission.

**Table 1.** Demographics information of patients included in the study (Adapted from Follin-Arbelet et al (13)).

|  | **Ulcerative colitis**<br>(n = 238) | **Crohn’s disease**<br>(n = 371) |
|---|---|---|
| **Age** | 36.0 (19.0, 85.0) | 38.0 (19.0, 85.0) |
| Man | 146 (61%) | 200 (54%) |
| Woman | 92 (39%) | 171 (46%) |
| **Civil status** |  |  |
| Married | 87 (37%) | 117 (32%) |
| In relation | 76 (32%) | 100 (28%) |
| Single | 66 (28%) | 128 (35%) |
| Divorced | 8 (3.4%) | 14 (3.9%) |
| Widowed | 1 (0.4%) | 4 (1.1%) |
| **Working status** |  |  |
| Working | 173 (73%) | 228 (62%) |
| Student | 20 (8.4%) | 36 (9.9%) |
| Sick leave | 9 (3.8%) | 16 (4.4%) |
| Unemployed | 4 (1.7%) | 9 (2.5%) |
| Disability/Retired | 31 (13%) | 76 (21%) |
| **Self-reported COVID-19** |  |  |
| Not infected | 81 (35%) | 134 (36%) |
| Little sick | 62 (26%) | 87 (24%) |
| Moderately sick | 69 (29%) | 106 (29%) |
| Very sick | 22 (9.4%) | 38 (10%) |
| Hospitalized | 0 (0%) | 3 (0.8%) |
| **COVID-19 Vaccination** | 232 (100%) | 355 (98%) |

**Table 2.** Clinical and self-reported information of patients (Adapted from Follin-Arbelet et al (13)).

|  | **Ulcerative colitis**<br>(n = 238) | **Crohn’s disease**<br>(n = 371) |
|---|---|---|
| **Remission** | 165 (75%) | 279 (81%) |
| Missing | 17 (7.1%) | 25 (6.7%) |
| **IBD related surgery** | 28 (12%) | 175 (47%) |
| **Medical treatment** |  |  |
| Biologics and small molecules | 237 (100%) | 370 (100%) |
| Mesalamine | 60 (25%) | 13 (3.5%) |
| Immunosuppressant | 23 (9.7%) | 45 (12%) |
| Steroids | 9 (3.8%) | 14 (3.8%) |
| Antibiotics | 5 (2.1%) | 9 (2.4%) |
| **Voluntarily interrupted medications due to apprehension of COVID-19** | 9 (4.2%) | 12 (3.4%) |
| Missing | 25 (10.5%) | 16 (4.3%) |
| **Self-reported condition** |  |  |
| Unaffected | 154 (65%) | 180 (49%) |
| Slightly reduced | 68 (29%) | 145 (39%) |
| Poor | 13 (5.5%) | 36 (9.8%) |
| Very poor | 2 (0.8%) | 8 (2.2%) |
| **Self-reported quality of life<sup>a</sup>** | 8.0 (2.0, 10.0) | 7.0 (0.0, 10.0) |
| **How often worried about COVID-19** |  |  |
| Never | 194 (82%) | 288 (79%) |
| Some days | 35 (15%) | 69 (19%) |
| More than half of the days | 6 (2.5%) | 8 (2.2%) |
| Almost everyday | 1 (0.4%) | 1 (0.3%) |
| **GAD-7 score range** |  |  |
| [0-4] | 153 (68%) | 231 (64%) |
| [5-9] | 52 (23%) | 88 (24%) |
| [10-14] | 15 (6.7%) | 23 (6.4%) |
| [15-21] | 4 (1.8%) | 19 (5.3%) |
| Incomplete | 14 | 10 |
| **PHQ-9 score range** |  |  |
| [0-4] | 130 (58%) | 182 (50%) |
| [5-9] | 56 (25%) | 101 (28%) |
| [10-14] | 26 (12%) | 48 (13%) |
| [15-27] | 11 (4.9%) | 30 (8.3%) |
| Incomplete | 15 | 10 |

*<sup>a</sup> Self-reported quality of life from 0 (very bad) to 10 (excellent)*

A total of 387 patients (64%) reported a history of COVID-19, and 63 patients (10.5%) reported having been severely sick or hospitalized due to COVID-19. Fewer patients over 50 reported COVID-19 compared with younger patients (41% vs 71%, p-value<0.001, data not shown). Vaccination coverage was high (98%). Most patients (n=482, 80%) did not report worries about COVID-19 during the last week. A total of 121 patients (20%) had to cancel their appointment because of SARS-CoV-2 infection.

Almost all patients were satisfied with the information they had received at the outpatient clinic (>92%), and felt the consultations were safe (97%) (Additional file 1, table 1). About half of the patients (n=258, 43%) thought that medical treatment for IBD increased the risk of SARS-CoV-2 infection. Few patients did not adhere to medical treatment (n=21, 3.7%).

### Anxiety and depression symptoms

The mean GAD-7 score was 4.0 and mean PHQ-9 score was 5.5. There were 102 patients (16.7%) with a GAD-7 score of eight or more, and 115 patients (18.9%) met the criteria for depression with a PHQ-9 score of ten or more. Sixty-nine patients (7.9%) met the criteria for both anxiety and depression. Conversely, 384 patients (66%) had a GAD-7 score under the threshold of five for mild anxiety, and 312 (53%) had a PHQ-9 score under the threshold of five for mild depression.

Patients with CD reported higher PHQ-9 scores than patients with UC (mean 5.9 vs 4.9, p-value=0.036). Patients who reported to be worried about COVID-19 had higher GAD-7 scores (mean 6.9 vs 3.2, p-value<0.001). Patients who interrupted medical treatment had higher PHQ-9 scores than those who did not (mean 8.8 vs 5.4, p-value=0.005).

### Variables associated with anxiety and depression in the logistic regression models

Additional file 1 tables 2 and 3 summarize the results of univariate and multivariate logistic regression results.

**Table 3.** Logistic regression model for GAD-7 scores eight or higher. P-values < 0.05 are in bold.

|  |  | **Univariate regression** |  |  | **Multiple regression** |  |  | **Multiple regression model** |  |  |
| **Variable** | **N** | **OR** | **95% CI** | **p-value** | **OR** | **95% CI** | **p-value** | **OR** | **95% CI** | **p-value** |
|---|---|---|---|---|---|---|---|---|---|---|
| **COVID-19 history** | 578 |  |  |  |  |  |  |  |  |  |
| Little or moderately sick |  | — | — |  | — | — |  | — | — |  |
| Severely sick or hospitalized |  | 2.53 | 1.34-4.70 | **0.004** | 2.04 | 0.85-4.83 | 0.11 | 2.09 | 1.04-4.11 | **0.034** |
| Not infected |  | 0.93 | 0.57-1.51 | 0.8 | 0.80 | 0.40-1.57 | 0.5 | — | — |  |
| **Reported QoL** | 580 |  |  |  |  |  |  |  |  |  |
| Over median |  | — | — |  | — | — |  | — | — |  |
| Under median |  | 12.1 | 6.59-24.6 | **<0.001** | 13.6 | 6.59-31.0 | **<0.001** | 9.75 | 5.21-20.0 | **<0.001** |
| **Q3. Do you think that pandemic restrictions have been more interfering for you than for those without IBD?** |  |  |  |  |  |  |  |  |  |  |
|  | 573 |  |  |  |  |  |  |  |  |  |
| No |  | — | — |  | — | — |  | — | — |  |
| Yes |  | 5.27 | 3.01-9.21 | **<0.001** | 1.60 | 0.68-3.69 | 0.3 | 2.90 | 1.56-5.40 | **<0.001** |
| **Q10. Have you experienced that pandemic restrictions at the hospital brought difficulties?** |  |  |  |  |  |  |  |  |  |  |
|  | 582 |  |  |  |  |  |  |  |  |  |
| No |  | — | — |  | — | — |  | — | — |  |
| Yes |  | 3.66 | 1.96-6.72 | **<0.001** | 2.04 | 0.80-5.11 | 0.13 | 2.59 | 1.25-5.31 | **0.010** |

In the logistic regression model, self-reported quality-of-life under median (<8), severe COVID-19, experiencing hospital visits as difficult due to restriction measures (Question 10), and perceiving restrictions as more invasive than for people without IBD (Question 3) were significantly associated with a GAD-7 score of eight or more (Table 3). The area under the curve of the model is 0.797 (not shown).

Patients with self-reported QoL below the median were ten times more likely to report anxiety (OR=9.75, 95%CI: 5.21-20.0). Patients who reported a severe course of COVID-19 were more than twice as likely to report anxiety compared with patients not infected or with milder COVID-19 (OR=2.09, 95%CI: 1.04-4.11). Patients who thought that restrictions at the hospital caused difficulties, or who perceived restrictions as more invasive than for people without IBD, were also more likely to meet the criteria for anxiety (OR=2.59, 95%CI:1.25-5.31 and OR=2.90, 95%CI:1.56-5.40).

Self-reported QoL below the median, self-reported poor physical condition, severe COVID-19, unemployment or sick-leave, experiencing hospital visits as difficult due to restriction measures (Question 10), perceiving restrictions as more costly than for people without IBD (Question 4), and corticosteroids use were significantly associated with PHQ-9 scores of ten or more (Table 4). The area under the curve of the model is 0.843 (not shown).

**Table 4.** Logistic regression model for PHQ-9 score of 10 or higher. P-values < 0.05 are in bold.

|  |  | **Univariate regression** |  |  | **Multiple regression** |  |  | **Multiple regression model** |  |  |
| **Variable** | **N** | **OR** | **95% CI** | **p-value** | **OR** | **95% CI** | **p-value** | **OR** | **95% CI** | **p-value** |
|---|---|---|---|---|---|---|---|---|---|---|
| **COVID-19 history** | 578 |  |  |  |  |  |  |  |  |  |
| Little or moderately sick |  | — | — |  | — | — |  | — | — |  |
| Severely sick or hospitalized |  | 3.97 | 2.19-7.17 | **<0.001** | 3.69 | 1.52-9.02 | **0.004** | 3.55 | 1.75-7.19 | **<0.001** |
| Not infected |  | 1.34 | 0.84-2.13 | 0.2 | 1.16 | 0.56-2.38 | 0.7 | — | — |  |
| **Reported QoL** | 577 |  |  |  |  |  |  |  |  |  |
| Over median |  | — | — |  | — | — |  | — | — |  |
| Under median |  | 12.0 | 6.78-23.1 | **<0.001** | 11.7 | 5.49-27.5 | **<0.001** | 8.06 | 4.36-16.0 | **<0.001** |
| **Self-reported condition poor or very poor** |  |  |  |  |  |  |  |  |  |  |
|  | 584 |  |  |  |  |  |  |  |  |  |
| No |  | — | — |  | — | — |  | — | — |  |
| Yes |  | 7.45 | 4.24-13.3 | **<0.001** | 3.48 | 1.55-7.97 | **0.003** | 3.44 | 1.70-7.04 | **<0.001** |
| **Working status** | 577 |  |  |  |  |  |  |  |  |  |
| Working/Student |  | — | — |  | — | — |  | — | — |  |
| Disability/Retired |  | 1.63 | 0.95-2.73 | 0.066 | 1.06 | 0.46-2.42 | 0.9 | — | — |  |
| Sick leave/Unemployed |  | 7.11 | 3.43-15.1 | **<0.001** | 5.27 | 1.65-17.3 | **0.005** | 3.79 | 1.45-9.96 | **0.006** |
| **Steroids** | 583 |  |  |  |  |  |  |  |  |  |
| No |  | — | — |  | — | — |  | — | — |  |
| Yes |  | 4.39 | 1.83-10.5 | **<0.001** | 4.31 | 1.09-16.7 | **0.034** | 3.80 | 1.17-12.5 | **0.025** |
| **Q4. Do you think pandemic restrictions have cost you more than for those without IBD?** |  |  |  |  |  |  |  |  |  |  |
|  | 571 |  |  |  |  |  |  |  |  |  |
| No |  | — | — |  | — | — |  | — | — |  |
| Yes |  | 4.31 | 2.69-6.90 | **<0.001** | 1.34 | 0.52-3.43 | 0.5 | 1.98 | 1.07-3.63 | **0.028** |
| **Q10. Have you experienced that pandemic restrictions at the hospital brought difficulties?** |  |  |  |  |  |  |  |  |  |  |
|  | 581 |  |  |  |  |  |  |  |  |  |
| No |  | — | — |  | — | — |  | — | — |  |
| Yes |  | 4.97 | 2.72-9.08 | **<0.001** | 3.91 | 1.50-10.2 | **0.005** | 3.25 | 1.42-7.43 | **0.005** |

Patients with self-reported QoL below the median were eight times more likely to have PHQ-9 scores over the cutoff (OR=8.06, 95%CI:4.36-16.0). Patients reporting poor condition were over three times more likely to have depression (OR=3.44, 95%CI:1.70-7.04). Patients who reported having been severely sick or hospitalized due to COVID-19 were more than three times more likely to report depression than patients not infected or with milder COVID-19 (OR=3.55, 95%CI:1.75-7.19). Patients on sick-leave or unemployed were almost four times more likely to have depression (OR=3.79, 95%CI:1.45-9.96). Patients who thought that restrictions at the hospital caused difficulties, or who perceived restrictions as more costly for them than for people without IBD were also more likely to have depression (OR=3.25, 95%CI:1.42-7.43 and OR=1.98, 95%CI:1.07-3.63). Patients using steroids were nearly four times more likely to have depression (OR=3.80, 95%CI:1.17-12.5).

## Discussion

This study examined anxiety and depression in patients with IBD undergoing biological treatment two years after the onset of the COVID-19 pandemic, showing that approximately one-fifth of patients met criteria for clinically significant depression or anxiety. The prevalence of anxiety and depression in our cohort were comparable to estimates from studies conducted in the general Norwegian population during the pandemic (3,20). The proportion of IBD patients meeting the criteria for depression did not change compared with the first survey conducted during the first months of the pandemic, despite the easing of restrictions, and the mean PHQ-9 mean score remained stable (12). This suggests that most patients with IBD were resilient to stress related to the COVID-19 pandemic. It has been hypothesized that the experience of dealing with a chronic disease may have prepared patients to cope with the distress caused by COVID-19 (21). However, the proportion of patients meeting the criteria for anxiety and the mean GAD-7 score increased slightly compared with the previous study though (12.5% in 2020 vs 16.7% in 2022). Similarly, in the Norwegian general population, levels of anxiety tended to decrease during the first 20 months of the pandemic, although a small subgroup developed persistent anxiety (4). A Norwegian cohort study indicated a reduction in mental distress, assessed via the HSCL, during the initial two years of the pandemic, and that vaccination against SARS-CoV-2 was associated with reduced distress (7). Similarly, a Japanese national survey found a decrease in anxiety among IBD patients following the vaccination campaign (22). However, the present study did not reproduce these findings, even though almost all patients had been vaccinated after the 2020 study.

Two thirds of patients had contracted COVID-19, an anticipated increase from the first study. Patients who reported being severely sick or hospitalized due to COVID-19 were more likely to report anxiety and depression. Consistent with this finding, in the initial 2020 study, patients who experienced COVID-19 symptoms were also more likely report anxiety (12). This association may reflect health-related anxiety caused by their awareness of vulnerability to COVID-19 and its long-term complications. Conversely, patients with underlying mental disorders may assess the severity of COVID-19 symptoms more negatively; however, this study was not designed to establish causality of severe COVID-19 for mental illness. This finding aligns with other studies showing a persistent impact of COVID-19 on mental health: an international study found a higher risk of depression among COVID-19 patients bedridden for longer than seven days (23) and a large register-based study found increased risk of mental disorder following COVID-19, particularly in cases requiring hospital admission (24).

A self-reported QoL score of eight or higher was strongly associated with lower risk of anxiety or depression and was therefore an indication of their mental health. Notably, patients with CD reported lower QoL and higher depression scores compared to patients with UC. Consistent with this finding, a population-based Norwegian study of IBD patients diagnosed before the COVID-19 pandemic found that symptoms of depression were associated with reduced health-related quality-of-life (10).

In our previous study from the early pandemic phase, reporting a reduced physical condition or a high symptom burden was strongly associated with anxiety and depression (12). This finding was partially replicated, as patients who rated their condition as poor or very poor were more likely to suffer from depression.

Few patients reported that hospital visits were difficult due to the COVID-19 pandemic mitigating measures, but among those who did, this experience was strongly associated with anxiety and depression. Facilitating access to healthcare and IBD specialists may therefore help reduce depression and anxiety. In the first study, report of being afraid to go to the hospital was associated with anxiety and depression (12); reassuringly, in the present follow-up study most patients felt safe when visiting the IBD outpatient clinic.

Patients with IBD who felt more affected by the pandemic than individuals without IBD also had higher anxiety and depression scores. As a matter of fact, pandemic mitigating measures enforced at the clinic were practically impacting this group of patients who need frequent hospital visits, especially early in the pandemic when restrictions were stricter. In a multicentre survey in Spain showed that patients with IBD who had difficulty adapting to social distancing measures or who experienced isolation during lockdown had a higher risk of anxiety and depression (25). These data underscore valid concerns regarding disease surveillance, infection control, medication safety protocols, and the psychological impact of managing a chronic condition amidst a public health emergency.

Being unemployed or on sick leave was associated with depression. This finding is consistent with the 2020 study, the proportion of patients unemployed or on sick leave remaining stable (12). Socioeconomic challenges during the pandemic may have added to the distress of these patients (2,5,6); conversely mental illness itself could lead to sick leave or unemployment.

According to clinical guidelines, corticosteroids are prescribed for limited periods in response to flares of disease activity, and they require close monitoring of IBD symptoms and side effects. Few patients were receiving corticosteroids at the time of the survey. Corticosteroids use was associated with depression in this cohort, even after adjusting for the reported condition in the regression model. Mood disorder is a known side effect of corticosteroid therapy (26), and this finding highlights the importance of steroid-sparing treatment strategies and monitoring for psychological adverse effects.

Typically, patients with IBD have a higher prevalence of mental illness than the general population (8,10) and reduced treatment adherence is a known issue among IBD patients with depression (8). A Korean survey during the COVID-19 pandemic also found reduced treatment adherence in IBD patients with anxiety, as assessed by Hospital Anxiety and Depression Scale (27). Almost half of the patients reported being worried about the safety of IBD medical treatment, a slight increase from 2020 (11,13). Despite this fact, there were few cases of self-initiated treatment discontinuation in our cohort. Nevertheless, patients who dropped treatment had higher PHQ-9 scores.

### Strengths and limitations

A substantial number of patients were included, and the data completeness was high, with no discernible pattern in patients who did not fully complete the questionnaires. The use of internationally validated standardised questionnaires for anxiety and depression facilitates comparison with other studies conducted on similar patient populations. The in-house questionnaire covered multiple aspects of the patient journey. Its items were adapted from our previous study to facilitate comparisons across two timepoints. As the 2020 and 2022 studies are repeated cross-sectional studies, they cannot evaluate evolution at the individual level nor establish causal inference. The study was conducted at a single centre and included only patients receiving biologics therapy, potentially limiting generalizability.

Regression models including many possible variables have inherent limitations: missing data would reduce precision by reducing the number of individuals. Some binary variables categories had few individuals, which precludes the use of these variables in regression models. It was not feasible to estimate whether vaccination was associated with anxiety and depression as very few patients were not vaccinated.

Patients tend to answer coherently to related items of the questionnaire. Highly correlated covariates, especially groups of related questions in this case, could yield imprecision and instability when building regression models. In the presence of correlation, logistic regression model selected the variable most strongly associated with the outcome. Several items of the questionnaire related to the difficulties of patient’s experience were indeed also associated with increased anxiety and depression in the univariate regression analysis.

Variables who are close “synonymous” with the outcome are expected to be significant in regression models. For example, patients who were more often worried about COVID-19 were more likely to show a higher GAD-7 score in the univariate regression since health-related items of the GAD-7 questionnaire being indeed almost equivalent to this question.

The primary purpose of the study was not to predict the risk of mental illness from the collected explanatory variables nor to substitute validated psychometric tools. While the logistic regression models exhibited low sensitivity, they demonstrated good specificity for predicting GAD-7 and PHQ-9 scores above the threshold.

## Conclusion

Two years into the COVID-19 pandemic, the prevalence of anxiety and depression among patients attending the IBD outpatient clinic were comparable to the general Norwegian population. The prevalence of anxiety increased slightly from 2020, notably among patients who experienced severe COVID-19. Further investigation is needed to confirm the persistence of these findings and to better understand the specific impact of severe COVID-19 on mental health.

Identified risk factors for anxiety and depression were limited to small subgroups of patients; they encompass clinical characteristics, actionable practical challenges within the outpatient clinic, and socio-professional difficulties exacerbated by the pandemic. Experiencing that restrictions at the outpatient clinic brought difficulties was associated with anxiety and depression, highlighting the need for facilitating access to medical follow-up, and pondering alternative approaches, for example telemedicine and homecare. Steroid-induced mood disorders, a well-recognized risk, may necessitate treatment discontinuation.

The results of this study emphasize the importance of mental health screening in IBD care and provide insights for identifying patients at elevated risk of mental disorders. Addressing psychological disorders may simultaneously improve quality of life and improve treatment adherence. Further research is required to confirm the validity of these findings in the post-pandemic context, and among IBD patients who were not treated with biologics.

## Data Availability

The data underlying this article will be shared at reasonable request to the corresponding author.

## Declarations

### Ethical statement and consent

This study was conducted as health services research in accordance with Norwegian regulations and the Norwegian Data Protection Authority’s requirements. The Regional Committee for Medical and Health Research Ethics south-east (REK Sør-Øst) waived approval, according to regulation for research on health services quality. The local Data Protection Officer at Oslo University Hospital approved the study through a Data Protection Impact Assessment [DPIA OUS 7773893]. This study was performed in line with the principles of the Declaration of Helsinki.

All patients received verbal and written information prior to the study and provided written informed consent for participate. Consent for publication is not applicable as no personal or clinical details of individual participants compromise anonymity.

### Data availability statement

The data underlying this article will be shared at reasonable request to the corresponding author.

### Authors contributions

KM and BM contributed to the study conception and design. Data collection was performed by KM, and BM. Data analysis was performed by BF and BM. The first draft of the manuscript was written by BF and BM. All authors read and approved of the final manuscript.

## References

1. Ahmed N, Barnett P, Greenburgh A, Pemovska T, et al. Mental health in Europe during the COVID-19 pandemic: a systematic review. Lancet Psychiatry. 2023 Jul;10(7):537–556. doi: 10.1016/S2215-0366(23)00113-X.

2. Ebrahimi O V, Hoffart A, Johnson S U. (2021). Physical Distancing and Mental Health During the COVID-19 Pandemic: Factors Associated With Psychological Symptoms and Adherence to Pandemic Mitigation Strategies. Clinical Psychological Science, 9(3), 489–506. doi: 10.1177/2167702621994545

3. Ebrahimi OV, Bauer DJ, Hoffart A, Johnson SU. A critical period for pandemic adaptation: The evolution of depressive symptomatology in a representative sample of adults across a 17-month period during COVID-19. J Psychopathol Clin Sci. 2022 Nov;131(8):881–894. doi: 10.1037/abn0000786.

4. Hoffart A, Bauer DJ, Johnson SU, Ebrahimi OV. Anxiety in the adult population from the onset to termination of social distancing protocols during the COVID-19: a 20-month longitudinal study. Sci Rep. 2022 Oct 25;12(1):17846. doi: 10.1038/s41598-022-22686-z.

5. Pfefferbaum B, North CS. Mental Health and the Covid-19 Pandemic. N Engl J Med. 2020 Aug 6;383(6):510–512. doi: 10.1056/NEJMp2008017.

6. Schou-Bredal I, Grimholt TK, Bonsaksen T, et al. Psychological responses and associated factors during the initial lockdown due to the corona disease epidemic (COVID-19) among Norwegian citizens. J Ment Health. 2023 Dec;32(6):1057–1064. doi: 10.1080/09638237.2021.1952949.

7. Lu L, Hannigan LJ, Brandlistuen RE, et al. Mental Distress Among Norwegian Adults During the COVID-19 Pandemic: Predictors in Initial Response and Subsequent Trajectories. Int J Public Health. 2023 Oct 25;68:1606164. doi: 10.3389/ijph.2023.1606164.

8. Barberio B, Zamani M, Black CJ, Savarino EV, Ford AC. Prevalence of symptoms of anxiety and depression in patients with inflammatory bowel disease: a systematic review and meta-analysis. Lancet Gastroenterol Hepatol. 2021 May;6(5):359–370. doi: 10.1016/S2468-1253(21)00014-5.

9. Massironi S, Pigoni A, Vegni EAM, et al. The Burden of Psychiatric Manifestations in Inflammatory Bowel Diseases: A Systematic Review With Meta-analysis. Inflamm Bowel Dis. 2025 May 12;31(5):1441–1459. doi: 10.1093/ibd/izae206. PMID: 39270637.

10. Olsen BC, Opheim R, Kristensen VA, et al. Health-related quality of life in patients with newly diagnosed inflammatory bowel disease: an observational prospective cohort study (IBSEN III). Qual Life Res. 2023 Oct;32(10):2951–2964. doi: 10.1007/s11136-023-03435-9.

11. Moum KM, Moum B, Opheim R. Patients with inflammatory bowel disease on immunosuppressive drugs: perspectives’ on COVID-19 and health care service during the pandemic. Scand J Gastroenterol. 2021 May;56(5):545–551. doi: 10.1080/00365521.2021.1901308.

12. Opheim R, Moum KM, Småstuen MC, Moum B. The impact of restrictions on psychological outcomes in patients with inflammatory bowel disease on biological treatment during the coronavirus pandemic in Norway. Qual Life Res. 2023 Mar;32(3):691–699. doi: 10.1007/s11136-022-03254-4.

13. Follin-Arbelet B, Moum KM, Moum B. Patients’ Experiences at the Inflammatory Bowel Disease Outpatient Clinic During the Pandemic—Healthcare Service Offer and Apprehension of Consequences of COVID-19. JCC Plus: e70004. doi: 10.1002/jcc5.70004.

14. Kamath C, Brenner EJ. The safe use of inflammatory bowel disease therapies during the COVID-19 pandemic. Curr Res Pharmacol Drug Discov. 2022;3:100101. doi: 10.1016/j.crphar.2022.100101.

15. Kroenke K, Spitzer RL, Williams JB. The PHQ-9: validity of a brief depression severity measure. J Gen Intern Med. 2001 Sep;16(9):606–13. doi: 10.1046/j.1525-1497.2001.016009606.x.

16. Levis B, Benedetti A, Thombs BD; DEPRESsion Screening Data (DEPRESSD) Collaboration. Accuracy of Patient Health Questionnaire-9 (PHQ-9) for screening to detect major depression: individual participant data meta-analysis. BMJ. 2019 Apr 9;365:l1476. doi: 10.1136/bmj.l1476.

17. Bernstein CN, Zhang L, Lix LM, et al. The Validity and Reliability of Screening Measures for Depression and Anxiety Disorders in Inflammatory Bowel Disease. Inflamm Bowel Dis. 2018 Aug 16;24(9):1867–1875. doi: 10.1093/ibd/izy068.

18. Spitzer RL, Kroenke K, Williams JB, Löwe B. A brief measure for assessing generalized anxiety disorder: the GAD-7. Arch Intern Med. 2006 May 22;166(10):1092–7. doi: 10.1001/archinte.166.10.1092.

19. Johnson SU, Ulvenes PG, Øktedalen T, Hoffart A. Psychometric Properties of the General Anxiety Disorder 7-Item (GAD-7) Scale in a Heterogeneous Psychiatric Sample. Front Psychol. 2019 Aug 6;10:1713. doi: 10.3389/fpsyg.2019.01713.

20. Lu L, Wang Y, Ebrahimi OV, et al. Long-term psychological effects of COVID-19-related quarantine: an observational study of three cohorts in Norway and Iceland. BMC Med. 2025 Sep 25;23(1):519. doi: 10.1186/s12916-025-04349-8.

21. Shaffer SR, Jackson GL, Chochinov S, et al. The Impact of COVID-19 on Health Anxiety and Perceived Stress Among Persons with IBD: A Population-representative Study. J Can Assoc Gastroenterol. 2023 Nov 12;6(6):244–254. doi: 10.1093/jcag/gwad047.

22. Nakase H, Wagatsuma K, Nojima M, et al. Anxiety and behavioral changes in Japanese patients with inflammatory bowel disease due to COVID-19 pandemic: a national survey. J Gastroenterol. 2023 Mar;58(3):205–216. doi: 10.1007/s00535-022-01949-6.

23. Magnúsdóttir I, Lovik A, Unnarsdóttir AB, et al. Acute COVID-19 severity and mental health morbidity trajectories in patient populations of six nations: an observational study. Lancet Public Health. 2022 May;7(5):e406–e416. doi: 10.1016/S2468-2667(22)00042-1

24. Xie Y, Xu E, Al-Aly Z. Risks of mental health outcomes in people with covid-19: cohort study. BMJ. 2022 Feb 16;376:e068993. doi: 10.1136/bmj-2021-068993.

25. Hernández Camba A, Ramos L, Madrid Álvarez MB, et al. Psychosocial impact of the COVID-19 pandemic on patients with inflammatory bowel disease in Spain. A post lockdown reflection. Gastroenterol Hepatol. 2022 Nov;45(9):668–676. doi: 10.1016/j.gastrohep.2021.08.007.

26. Ali S, Paul S, Yakkali S, Teresa Selvin S, et al. Glucocorticoids-Induced Neuropsychiatric Disorders in Patients With Inflammatory Bowel Disease: A Systematic Review. Cureus. 2022 Sep 9;14(9):e28981. doi: 10.7759/cureus.28981.

27. Ryu JE, Kang SG, Jung SH, et al. Psychological Effects and Medication Adherence among Korean Patients with Inflammatory Bowel Disease during the Coronavirus Disease 2019 Pandemic: A Single-Center Survey. J Clin Med. 2022 May 27;11(11):3034. doi: 10.3390/jcm11113034.

