## Additional files 1 for "Anxiety and depression in patients with inflammatory bowel disease undergoing biologic therapy: a follow up study in the later phase of the COVID-19 pandemic"

Supplementary table 1. Patients’ perspectives about the COVID-19 pandemic.

| **Questions** | **All patients**<br>(n = 609) |
| --- | --- |
| **Q1. Have you been more afraid of COVID-19 than those without IBD?** | |
| Yes | 180 (30%) |
| **Q2. Have you been more cautious than those without IBD?** | |
| Yes | 249 (42%) |
| **Q3. Do you think pandemic restrictions have been more interfering for you than for those without IBD?** | |
| Yes | 66 (11%) |
| **Q4. Do you think pandemic restrictions have cost you more than for those without IBD?** | |
| Yes | 105 (18%) |
| **Q5. Have your social circle understanding for your vulnerability to COVID-19?** | |
| Yes | 417 (70%) |
| **Q6. Have you an increased risk of SARS-CoV-2 infection because of IBD?** | |
| Yes | 113 (19%) |
| No | 204 (34%) |
| Uncertain | 287 (48%) |
| **Q7. Have you an increased risk of SARS-CoV-2 infection because of treatment for IBD?** | |
| Yes | 258 (43%) |
| No | 116 (19%) |
| Uncertain | 231 (38%) |
| **Q8. Have you an increased risk of SARS-CoV-2 infection or COVID-19 disease because of active IBD?** | |
| Yes | 113 (19%) |
| No | 86 (14%) |
| Uncertain | 404 (67%) |
| **Q9. Have you an increased risk of severe COVID-19 disease if infected?** | |
| Yes | 130 (22%) |
| No | 147 (24%) |
| Uncertain | 327 (54%) |
| **Q10. Have you experienced that pandemic restrictions at the hospital brought difficulties?** | |
| Yes | 52 (8.6%) |
| **Q11. Do you feel the hospital consultation was safe?** | |
| Yes | 584 (97%) |
| **Q12. Was the information given at the hospital about COVID-19 adequate?** | |
| Yes | 550 (92%) |
| **Q13. Was the information given at the hospital about the COVID-19 vaccine adequate?** | |
| Yes | 567 (95%) |
| **Q14. Was other information given at the hospital about IBD treatment adequate?** | |
| Yes | 554 (93%) |
| **Q15. Have you preferred phone consultations over hospital visits?** | |
| Yes | 61 (10%) |
| **Q16. Have you cancelled or postponed a hospital visit because of SARS-CoV-2 infection?** | |
| Yes | 121 (20%) |

Supplementary table 2: Summary of logistic regression models for anxiety disorder (GAD-7 score of 8 or more). P-values<0.05 in bold. (N is the number of patients without missing answers).

| | | **Univariate regression** | | | **Multiple regression** | | | **Regression model** | | |
|---|---|---|---|---|---|---|---|---|---|---|
| **Covariate** | **N** | **OR** | **95% CI** | **p-value** | **OR** | **95% CI** | **p-value** | **OR** | **95% CI** | **p-value** |
| **Age** | 584 | | | | | | | | | |
| Over 50 | | 0.61 | 0.34-1.04 | 0.084 | 0.73 | 0.32-1.62 | 0.5 | | | |
| **Sex** | 585 | | | | | | | | | |
| Woman | | 1.82 | 1.19-2.82 | **0.006** | 2.05 | 1.13-3.74 | **0.018** | | | |
| **Diagnosis** | 585 | | | | | | | | | |
| Crohn's disease | | 1.11 | 0.72-1.74 | 0.6 | 0.99 | 0.52-1.92 | >0.9 | | | |
| **University education** | 585 | | | | | | | | | |
| | | 0.85 | 0.55-1.32 | 0.5 | 0.87 | 0.47-1.62 | 0.7 | | | |
| **In a relation** | 585 | | | | | | | | | |
| | | 1.04 | 0.67-1.64 | 0.9 | 1.50 | 0.83-2.75 | 0.2 | | | |
| **Working status** | 578 | | | | | | | | | |
| Working/Student | | — | — | | — | — | | | | |
| Disability/Retired | | 1.21 | 0.68-2.09 | 0.5 | 0.88 | 0.37-2.00 | 0.8 | | | |
| Sick leave/Unemployed | | 3.03 | 1.43-6.19 | **0.003** | 1.74 | 0.59-5.08 | 0.3 | | | |
| **COVID-19 history** | 578 | | | | | | | | | |
| Little or moderately sick | | — | — | | — | — | | — | — | |
| Severely sick or hospitalized | | 2.53 | 1.34-4.70 | **0.004** | 2.04 | 0.85-4.83 | 0.11 | 2.09 | 1.04-4.11 | **0.034** |
| Not infected | | 0.93 | 0.57-1.51 | 0.8 | 0.80 | 0.40-1.57 | 0.5 | — | — | |
| **Remission** | 545 | | | | | | | | | |
| No | | 1.59 | 0.95-2.61 | 0.069 | | | | | | |
| **Self-reported condition poor or very poor** | 585 | | | | | | | | | |
| | | 4.29 | 2.41-7.57 | **<0.001** | 1.82 | 0.81-4.05 | 0.14 | | | |
| **Voluntarily interrupted medications** | 548 | | | | | | | | | |
| | | 2.09 | 0.72-5.35 | 0.14 | | | | | | |
| **Mesalamine** | 584 | | | | | | | | | |
| | | 1.24 | 0.64-2.26 | 0.5 | 1.74 | 0.70-4.24 | 0.2 | | | |
| **Immunosuppressant** | 584 | | | | | | | | | |

| | | | | | | | | | | |
|---|---|---|---|---|---|---|---|---|---|---|
| | | 1.89 | 1.03-3.36 | **0.033** | 2.28 | 0.99-5.19 | **0.050** | | | |
| **Steroids** | 584 | | | | | | | | | |
| | | 2.15 | 0.81-5.18 | 0.10 | 0.90 | 0.19-3.58 | 0.9 | | | |
| **Operated because of IBD** | 583 | | | | | | | | | |
| | | 0.78 | 0.49-1.24 | 0.3 | 0.53 | 0.27-1.03 | 0.064 | | | |
| **Worries about COVID-19** | 581 | | | | | | | | | |
| | | 3.75 | 2.34-5.98 | **<0.001** | 1.63 | 0.84-3.15 | 0.15 | | | |
| **Reported QoL** | 580 | | | | | | | | | |
| Under median | | 12.1 | 6.59-24.6 | **<0.001** | 13.6 | 6.59-31.0 | **<0.001** | 9.75 | 5.21-20.0 | **<0.001** |
| **Q1. Have you been more afraid of COVID-19 than those without IBD?** | | | | | | | | | | |
| | 573 | | | | | | | | | |
| Yes | | 2.41 | 1.55-3.74 | **<0.001** | 0.97 | 0.44-2.14 | >0.9 | | | |
| **Q2. Have you been more cautious than those without IBD?** | | | | | | | | | | |
| | 573 | | | | | | | | | |
| Yes | | 2.17 | 1.41-3.36 | **<0.001** | 1.04 | 0.46-2.31 | >0.9 | | | |
| **Q3. Do you think that pandemic restrictions have been more interfering for you than for those without IBD?** | | | | | | | | | | |
| | 573 | | | | | | | | | |
| Yes | | 5.27 | 3.01-9.21 | **<0.001** | 1.60 | 0.68-3.69 | 0.3 | 2.90 | 1.56-5.40 | **<0.001** |
| **Q4. Do you think that pandemic restrictions have cost you more than for those without IBD?** | | | | | | | | | | |
| | 572 | | | | | | | | | |
| Yes | | 3.87 | 2.36-6.30 | **<0.001** | 1.73 | 0.71-4.17 | 0.2 | | | |
| **Q5. Have your social circle understanding for your vulnerability to COVID-19?** | | | | | | | | | | |
| | 571 | | | | | | | | | |
| Yes | | 1.39 | 0.86-2.31 | 0.2 | 1.03 | 0.52-2.10 | >0.9 | | | |
| **Q6. Have you an increased risk of SARS-CoV2 infection because of IBD?** | | | | | | | | | | |
| | 582 | | | | | | | | | |
| No | | — | — | | — | — | | | | |
| Yes | | 1.86 | 1.04-3.32 | **0.034** | 0.77 | 0.32-1.85 | 0.6 | | | |
| Not sure | | 1.00 | 0.61-1.66 | >0.9 | 0.64 | 0.29-1.43 | 0.3 | | | |
| **Q7. Have you an increased risk of SARS-CoV2 infection because of treatment for IBD?** | | | | | | | | | | |
| | 583 | | | | | | | | | |
| No | | — | — | | — | — | | | | |
| Yes | | 1.80 | 0.97-3.53 | 0.071 | 0.75 | 0.29-1.92 | 0.5 | | | |
| Not sure | | 1.40 | 0.74-2.79 | 0.3 | 1.56 | 0.59-4.22 | 0.4 | | | |
| **Q8. Have you an increased risk of Sars-CoV2 infection or COVID-19 disease because of active IBD?** | | | | | | | | | | |

| | | | | | | | | | | |
|---|---|---|---|---|---|---|---|---|---|---|
| | 581 | | | | | | | | | |
| No | | — | — | | — | — | | | | |
| Yes | | 1.87 | 0.88-4.22 | 0.11 | 0.94 | 0.31-2.86 | >0.9 | | | |
| Not sure | | 1.39 | 0.72-2.89 | 0.4 | 1.61 | 0.60-4.50 | 0.3 | | | |
| **Q9. Have you an increased risk of severe COVID-19 disease if infected?** | | | | | | | | | | |
| | 582 | | | | | | | | | |
| No | | — | — | | — | — | | | | |
| Yes | | 2.39 | 1.28-4.59 | **0.007** | 1.48 | 0.58-3.83 | 0.4 | | | |
| Not sure | | 1.38 | 0.79-2.51 | 0.3 | 0.91 | 0.40-2.11 | 0.8 | | | |
| **Q10. Have you experienced that pandemic restrictions at the hospital brought difficulties?** | | | | | | | | | | |
| | 582 | | | | | | | | | |
| Yes | | 3.66 | 1.96-6.72 | **<0.001** | 2.04 | 0.80-5.11 | 0.13 | 2.59 | 1.25-5.31 | **0.010** |
| **Q11. Do you feel the hospital consultation was safe?** | | | | | | | | | | |
| | 583 | | | | | | | | | |
| No | | 1.94 | 0.68-4.91 | 0.2 | 0.42 | 0.09-1.76 | 0.3 | | | |
| **Q12. Was the information given at the hospital about COVID-19 adequate?** | | | | | | | | | | |
| | 577 | | | | | | | | | |
| No | | 1.70 | 0.82-3.32 | 0.13 | 1.2 | 0.31-4.51 | 0.8 | | | |
| **Q13. Was the information given at the hospital about the COVID-19 vaccine adequate?** | | | | | | | | | | |
| | 578 | | | | | | | | | |
| No | | 1.35 | 0.52-3.05 | 0.5 | 0.73 | 0.17-2.89 | 0.7 | | | |
| **Q14. Was other information given at the hospital about IBD treatment adequate?** | | | | | | | | | | |
| | 573 | | | | | | | | | |
| No | | 1.07 | 0.42-2.38 | 0.9 | 0.64 | 0.13-2.91 | 0.6 | | | |
| **Q15. Have you preferred phone consultations over hospital visits?** | | | | | | | | | | |
| | 579 | | | | | | | | | |
| Yes | | 1.37 | 0.69-2.58 | 0.3 | 1.59 | 0.59-4.11 | 0.3 | | | |
| **Q16. Have you cancelled or postponed a hospital visit because of SARS-CoV-2 infection?** | | | | | | | | | | |
| | 581 | | | | | | | | | |
| Yes | | 0.93 | 0.52-1.57 | 0.8 | 0.52 | 0.23-1.10 | 0.10 | | | |

Supplementary table 3: Summary of logistic regression models for depressive disorder (PHQ-9 score of 10 or more). P-values<0.05 in bold.

| | | **Univariate regression** | | | **Multiple regression** | | | **Model regression** | | |
|---|---|---|---|---|---|---|---|---|---|---|
| **Covariate** | **N** | **OR** | **95% CI** | **p-value** | **OR** | **95% CI** | **p-value** | **OR** | **95% CI** | **p-value** |
| **Age** | 583 | | | | | | | | | |
| Over 50 | | 0.69 | 0.40-1.14 | 0.2 | 1.11 | 0.48-2.49 | 0.8 | | | |
| **Sex** | 584 | | | | | | | | | |
| Woman | | 1.55 | 1.03-2.33 | **0.037** | 1.65 | 0.89-3.07 | 0.11 | | | |
| **Diagnosis** | 584 | | | | | | | | | |
| Crohn's disease | | 1.39 | 0.90-2.15 | 0.14 | 1.35 | 0.67-2.80 | 0.4 | | | |
| **University education** | 584 | | | | | | | | | |
| | | 0.76 | 0.50-1.16 | 0.2 | 0.98 | 0.52-1.87 | >0.9 | | | |
| **In a relation** | 584 | | | | | | | | | |
| | | 0.65 | 0.43-0.98 | **0.038** | 0.82 | 0.45-1.52 | 0.5 | | | |
| **Working status** | 577 | | | | | | | | | |
| Working/Student | | — | — | | — | — | | — | — | |
| Disability/Retired | | 1.63 | 0.95-2.73 | 0.066 | 1.06 | 0.46-2.42 | 0.9 | — | — | |
| Sick leave/Unemployed | | 7.11 | 3.43-15.1 | **<0.001** | 5.27 | 1.65-17.3 | **0.005** | 3.79 | 1.45-9.96 | **0.006** |
| **COVID-19 history** | 578 | | | | | | | | | |
| Little or moderately sick | | — | — | | — | — | | — | — | |
| Severely sick or hospitalized | | 3.97 | 2.19-7.17 | **<0.001** | 3.69 | 1.52-9.02 | **0.004** | 3.55 | 1.75-7.19 | **<0.001** |
| Not infected | | 1.34 | 0.84-2.13 | 0.2 | 1.16 | 0.56-2.38 | 0.7 | — | — | |
| **Remission** | 543 | | | | | | | | | |
| No | | 2.08 | 1.28-3.33 | **0.002** | | | | | | |
| **Self-reported condition poor or very poor** | 584 | | | | | | | | | |
| | | 7.45 | 4.24-13.3 | **<0.001** | 3.48 | 1.55-7.97 | **0.003** | 3.44 | 1.70-7.04 | **<0.001** |
| **Voluntarily interrupted medications** | 549 | | | | | | | | | |
| | | 2.90 | 1.11-7.19 | **0.024** | | | | | | |
| **Mesalamine** | 583 | | | | | | | | | |
| | | 0.94 | 0.48-1.73 | 0.8 | 2.70 | 0.99-7.17 | **0.048** | | | |
| **Immunosuppressant** | 583 | | | | | | | | | |
| | | 1.73 | 0.95-3.04 | 0.062 | 1.27 | 0.51-3.07 | 0.6 | | | |
| **Steroids** | 583 | | | | | | | | | |

| | | | | | | | | | | | |
|---|---|---|---|---|---|---|---|---|---|---|---|
| | | 4.39 | 1.83-10.5 | **<0.001** | | 4.31 | 1.09-16.7 | **0.034** | 3.80 | 1.17-12.5 | **0.025** |
| **Operated because of IBD** | 582 | | | | | | | | | | |
| | | 1.25 | 0.81-1.90 | 0.3 | | 0.93 | 0.47-1.85 | 0.8 | | | |
| **Worries about COVID-19** | 578 | | | | | | | | | | |
| | | 4.08 | 2.58-6.44 | **<0.001** | 1.79 | 0.88-3.63 | 0.11 | | | | |
| **Reported QoL** | 577 | | | | | | | | | | |
| Under median | | 12.0 | 6.78-23.1 | **<0.001** | 11.7 | 5.49-27.5 | **<0.001** | | 8.06 | 4.36-16.0 | **<0.001** |
| **Q1. Have you been more afraid of COVID-19 than those without IBD?** | | | | | | | | | | | |
| | 572 | | | | | | | | | | |
| Yes | | 2.00 | 1.31-3.06 | **0.001** | | 0.56 | 0.24-1.30 | 0.2 | | | |
| **Q2. Have you been more cautious than those without IBD?** | | | | | | | | | | | |
| | 572 | | | | | | | | | | |
| Yes | | 2.32 | 1.53-3.54 | **<0.001** | | 1.07 | 0.46-2.41 | 0.9 | | | |
| **Q3. Do you think pandemic restrictions have been more interfering for you than for those without IBD?** | | | | | | | | | | | |
| | 572 | | | | | | | | | | |
| Yes | | 4.46 | 2.56-7.74 | **<0.001** | | 1.43 | 0.56-3.53 | 0.4 | | | |
| **Q4. Do you think pandemic restrictions have cost you more than for those without IBD?** | | | | | | | | | | | |
| | 571 | | | | | | | | | | |
| Yes | | 4.31 | 2.69-6.90 | **<0.001** | | 1.34 | 0.52-3.43 | 0.5 | 1.98 | 1.07-3.63 | **0.028** |
| **Q5. Have your social circle understanding for your vulnerability to COVID-19?** | | | | | | | | | | | |
| | 571 | | | | | | | | | | |
| Yes | | 1.10 | 0.71-1.76 | 0.7 | | 0.76 | 0.37-1.58 | 0.5 | | | |
| **Q6. Have you an increased risk of SARS-CoV-2 infection because of IBD?** | | | | | | | | | | | |
| | 581 | | | | | | | | | | |
| No | | — | — | | | — | — | | | | |
| Yes | | 2.65 | 1.50-4.70 | **<0.001** | | 0.97 | 0.39-2.40 | >0.9 | | | |
| Not sure | | 1.44 | 0.88-2.40 | 0.2 | | 0.57 | 0.25-1.35 | 0.2 | | | |
| **Q7. Have you an increased risk of SARS-CoV-2 infection because of treatment for IBD?** | | | | | | | | | | | |
| | 582 | | | | | | | | | | |
| No | | — | — | | | — | — | | | | |
| Yes | | 2.79 | 1.49-5.66 | **0.002** | | 1.66 | 0.62-4.61 | 0.3 | | | |
| Not sure | | 1.69 | 0.87-3.51 | 0.14 | | 1.54 | 0.53-4.65 | 0.4 | | | |
| **Q8. Have you an increased risk of Sars-CoV-2 infection or COVID-19 disease because of active IBD?** | | | | | | | | | | | |

| | | | | | | | | | | |
|---|---|---|---|---|---|---|---|---|---|---|
| | 580 | | | | | | | | | |
| No | | — | — | | — | — | | | | |
| Yes | | 1.93 | 0.88-4.49 | 0.11 | 0.49 | 0.14-1.72 | 0.3 | | | |
| Not sure | | 1.96 | 1.01-4.20 | 0.061 | 1.47 | 0.50-4.50 | 0.5 | | | |
| **Q9. Have you an increased risk of severe COVID-19 disease if infected?** | | | | | | | | | | |
| | 581 | | | | | | | | | |
| No | | — | — | | — | — | | | | |
| Yes | | 2.99 | 1.58-5.86 | **<0.001** | 1.59 | 0.58-4.44 | 0.4 | | | |
| Not sure | | 2.11 | 1.20-3.90 | **0.013** | 1.60 | 0.67-4.03 | 0.3 | | | |
| **Q10. Have you experienced that pandemic restrictions at the hospital brought difficulties?** | | | | | | | | | | |
| | 581 | | | | | | | | | |
| Yes | | 4.97 | 2.72-9.08 | **<0.001** | 3.91 | 1.50-10.2 | **0.005** | 3.25 | 1.42-7.43 | **0.005** |
| **Q11. Do you feel the hospital consultation was safe?** | | | | | | | | | | |
| | 582 | | | | | | | | | |
| No | | 3.52 | 1.39-8.72 | **0.006** | 0.98 | 0.20-4.72 | >0.9 | | | |
| **Q12. Was the information given at the hospital about COVID-19 adequate?** | | | | | | | | | | |
| | 576 | | | | | | | | | |
| No | | 2.50 | 1.30-4.65 | **0.004** | 2.44 | 0.62-9.46 | 0.2 | | | |
| **Q13. Was the information given at the hospital about the COVID-19 vaccine adequate?** | | | | | | | | | | |
| | 577 | | | | | | | | | |
| No | | 1.61 | 0.69-3.44 | 0.2 | 0.58 | 0.12-2.49 | 0.5 | | | |
| **Q14. Was other information given at the hospital about IBD treatment adequate?** | | | | | | | | | | |
| | 571 | | | | | | | | | |
| No | | 1.55 | 0.69-3.19 | 0.3 | 0.49 | 0.09-2.50 | 0.4 | | | |
| **Q15. Have you preferred phone consultations over hospital visits?** | | | | | | | | | | |
| | 577 | | | | | | | | | |
| Yes | | 1.48 | 0.77-2.71 | 0.2 | 1.59 | 0.57-4.27 | 0.4 | | | |
| **Q16. Have you cancelled or postponed a hospital visit because of SARS-CoV-2 infection?** | | | | | | | | | | |
| | 578 | | | | | | | | | |
| Yes | | 1.57 | 0.95-2.52 | 0.069 | 1.57 | 0.74-3.26 | 0.2 | | | |
